# Diagnostic performance of the ERS childhood asthma algorithm in routine specialist care

**DOI:** 10.64898/2026.11.30.26369255

**Authors:** Mari Sasaki, Myrofora Goutaki, Carmen C.M. de Jong, Alexander Moeller, Jakob Usemann, Nicolas Regamey, the SPAC Study Team, Claudia E. Kuehni

## Abstract

**Background:** The ERS algorithm to diagnose asthma in school-age children consists of sequential diagnostic pathways combining spirometry, bronchodilator reversibility, fractional exhaled nitric oxide (FeNO), and bronchial challenge testing. Its applicability and diagnostic accuracy have not been evaluated in a large clinical cohort.

**Methods:** We analysed data from children aged 5-17 years referred with suspected asthma to nine paediatric pulmonology clinics in the Swiss Paediatric Airway Cohort. Using available test results, we retrospectively assigned each child to the corresponding ERS algorithm pathway and outcome. We calculated the algorithm’s applicability, sensitivity, specificity, and positive and negative predictive values (PPV, NPV) using the physician’s final diagnosis as the reference standard.

**Results:** Of 1,945 children (median age 9 years, IQR 7-12; 57% male) referred with suspected asthma, 1,386 (71%) had the required test results to reach an algorithm diagnosis. Among these, 65% received a physician diagnosis of asthma, while the algorithm classified only 23% as asthma. Compared to the physician diagnosis, the algorithm had 33% (95% CI: 30-36) sensitivity, 96% (95% CI: 94-97) specificity, 94% (95% CI: 91-96) PPV, and 43% (95% CI: 40-46) NPV. Most false-negative cases occurred in children with normal spirometry and FeNO (n = 921), for whom the algorithm did not recommend further testing, but 56% of these were diagnosed with asthma.

**Conclusion:** The ERS diagnostic algorithm showed moderate applicability and high specificity but low sensitivity in routine specialist care, highlighting the importance of clinical reassessment and further objective testing.

**Take-home message:** The ERS diagnostic algorithm for childhood asthma had high specificity but identified only one-third of children with physician-diagnosed asthma in specialist care, highlighting the importance of further assessment when initial test results are normal.

## Introduction

The European Respiratory Society (ERS) clinical practice guidelines for the diagnosis of asthma in children aged 5-16 years propose an algorithm (ERS algorithm) combining spirometry, bronchodilator reversibility (BDR), fractional exhaled nitric oxide (FeNO), and bronchial challenge tests (1). The ERS algorithm first separates children according to whether spirometry is abnormal (FEV₁/FVC below the lower limit of normal [LLN] or <80%, or FEV₁ below the LLN or <80% predicted) or normal, followed by additional tests within each branch. The algorithm confirms asthma mainly through two pathways: a positive BDR in a child with abnormal spirometry or a positive bronchial challenge test in a child with normal spirometry and elevated FeNO. The remaining pathways result in algorithm outcomes of either asthma unlikely or consideration of an alternative diagnosis. The recommendation for individual tests was based on systematic evidence reviews showing limited diagnostic accuracy. Therefore, the ERS guidelines recommend supporting asthma diagnosis by at least two positive tests. However, the proposed ERS algorithm was based solely on expert consensus, as no studies had evaluated the performance of test combinations or sequences. The clinical utility of the algorithm depends on both the performance of its individual tests and how they are combined into sequential diagnostic pathways (2). Evaluating the complete algorithm is essential to determine its applicability and overall diagnostic performance.

Clinical guidelines, including those for asthma diagnosis, are rarely evaluated after publication to assess their clinical utility in routine practice (3–5). In our previous analysis using a smaller dataset from the Swiss Paediatric Airway Cohort (SPAC), we found that the diagnostic algorithms proposed by the National Institute for Health and Care Excellence in 2017 and by Global Initiative for Asthma in 2019 were difficult to implement in Swiss settings because only a small proportion of children completed the required combinations of diagnostic tests, and the algorithms showed limited diagnostic performance (6–8). At the time of that analysis, the ERS guidelines had not been published.

In this study, we evaluated the ERS diagnostic algorithm in school-aged children with suspected asthma using data from a large multicentre clinical cohort. Specifically, we assessed the applicability of the ERS algorithm in routine specialist care, its performance against physician diagnosis, and the pathways contributing most to disagreement.

## Methods

### Swiss Paediatric Airway Cohort (SPAC) and study population

SPAC is a prospective multicentre study that consecutively invited 0-17-year-old children referred from their paediatricians to paediatric pulmonology clinics for evaluation of suspected asthma or other common respiratory problems (wheeze, chronic cough or exercise-induced symptoms). We did not invite children with rare lung diseases (e.g., cystic fibrosis) or with chronic respiratory conditions secondary to neuromuscular disorders or congenital malformations. The current analysis includes children aged 5-17 years newly referred with suspected asthma to nine participating clinics (Aarau, Basel, Bern, Chur, Horgen, Lausanne, Lucerne, Worb and Zurich), between 1 July 2017 and 14 May 2025, the date of data extraction for this analysis. We excluded children enrolled in the SPAC-asthma study, a nested project within SPAC that prospectively implemented a standardised diagnostic approach for asthma in selected clinics, which is closely based on the ERS algorithm (9). We included all eligible children without a formal sample size calculation.

The procedures of SPAC (clinicaltrials.gov NCT03505216) have been published previously (6, 10, 11). We extracted clinical data from the outpatient clinics, including test results, treatments, and diagnoses. Participants completed a standardised questionnaire at the time of the clinical visit and annually, about respiratory symptoms and treatments. Ethical approval was granted by the ethics committee of the canton of Bern (2016–02176) and all participating parents and adolescents aged 14 years or older provided written informed consent.

### Asthma diagnosis procedure and the clinical asthma diagnosis

Diagnostic procedures at the SPAC clinics followed local protocols and experienced staff conducted lung function tests according to published guidelines before paediatric pulmonologists established the final clinical diagnosis (12–14). At the first visit, children usually received clinical evaluation, FeNO measurement, spirometry, and allergy testing. Indications for BDR and bronchial challenge tests varied between clinics and over the study period. Some clinics performed BDR in all children at the first visit, whereas others performed it only in children with signs of airway obstruction. Some clinics routinely performed bronchial challenge tests in children with normal spirometry (instead of BDR) at the first visit, whereas others reserved them for a second visit in children with negative BDR results whose diagnosis remained uncertain after the first visit. For this analysis, we included the first visit and any bronchial challenge testing performed within 4 months as the initial assessment. Paediatric pulmonologists established the final diagnosis based on all available clinical and test information. We used physician-recorded definite or probable asthma, classified according to our standardised paediatric obstructive airway disease terminology, as the reference standard (15).

### Index test: ERS diagnostic algorithm

We considered diagnostic test results available when successfully completed and valid, and otherwise unavailable. We applied the 2021 ERS guideline-suggested cut-offs for all tests except methacholine challenge testing, for which we used centre-specific cut-offs of delivered methacholine dose causing a 20% fall in FEV1 (provocative dose (PD20)) because protocols differed (Supplementary table 1) (1). We did not evaluate the medication trial step because this was not routinely performed as described in the ERS guidelines or documented in a standardised way in the SPAC clinics. We describe the diagnostic test procedures in supplementary methods.

Using the available test results, we assigned each child to the corresponding algorithm pathway and classified them as having (1) an algorithm outcome of asthma (definite or probable), (2) an algorithm outcome of not asthma (including “asthma unlikely” and “consider an alternative diagnosis”), or (3) no final algorithm outcome because required test results were unavailable or they reached the medication trial step.

### Statistical analysis

We assessed the applicability of the ERS algorithm as the proportion of children reaching a final algorithm outcome and summarized their distribution across diagnostic pathways. We evaluated the algorithm performance using the physician diagnosis as the reference standard using sensitivity, specificity, positive predictive value (PPV), negative predictive value (NPV), and the Youden index with 95% confidence intervals (CI). We additionally calculated the proportion of children with a physician-diagnosed asthma within each pathway. Because ICS use at the clinical visit may affect the algorithm accuracy, we conducted a subgroup analysis stratified by ICS use. We defined ICS use at the clinical visit using parent-reported use of inhaled corticosteroids (ICS) or ICS combined with long-acting beta-agonist (ICS-LABA) in the previous 12 months or documentation in the medical record. As a sensitivity analysis, we repeated the subgroup analysis using only ICS use documented in the medical record, which was available for a subset of children.

To assess the robustness of our findings to the choice of reference standard, we repeated the main analyses using two alternative definitions of asthma. First, we defined asthma as physician-diagnosed definite asthma only and classified probable asthma and all other diagnoses as not asthma. Second, to reduce potential incorporation bias from using a physician diagnosis informed by the same tests included in the ERS algorithm, we used inhaled corticosteroids (ICS) or ICS combined with long-acting beta-agonist (ICS-LABA) treatment at the 1-year (or 2-year when unavailable) follow-up questionnaire as an alternative reference standard. We assumed that continued treatment over time reflected persistent or recurrent symptoms supporting an asthma diagnosis (16).

We performed complete-case analyses for each variable, using R version 4.4.1 with packages dplyr, ggplot2 and rspiro (17–20). The details of the variable definitions are in the supplementary method.

### Reporting

We followed the Standards for Reporting Diagnostic Accuracy Studies (STARD) check list (21).

## Results

### Study population

The analytic sample included 1,945 children aged 5-17 years newly referred to the SPAC clinics with suspected asthma. The median age was 9 years, 57% were boys (Table 1). Paediatric pulmonologists diagnosed asthma in 1,336 (69%) of the children. Compared with children who were not diagnosed with asthma, those diagnosed with asthma were more often boys (60% vs 50%) and slightly younger (9 years vs 10 years). They also more frequently reported respiratory symptoms in the previous 12 months, including wheeze (84% vs 53%), wheeze triggers, and respiratory-related emergency visits and hospitalisations. The proportion of children who used ICS or ICS-LABA at the visit was also higher in children diagnosed with asthma (48% vs 24%). Children who were not diagnosed with asthma received a range of diagnoses, including extra-thoracic or thoracic dysfunctional breathing, allergy related respiratory symptoms, and cough of unknown aetiology (Supplementary table 2).

**Table 1.** Clinical characteristics of 5-17-year-old children investigated for suspected asthma in the Swiss Paediatric Airway Cohort, shown by physician diagnosis of asthma (N = 1,945)

|  |  | Physician diagnosis |  |  |
|  | Overall<br>(N = 1,945) | Asthma<br>(n = 1,336) | Not asthma<br>(n = 609) | p-value |
|---|---|---|---|---|
| Male sex | 1,103 (57%) | 798 (60%) | 305 (50%) | <0.001 |
| Age in years | 9.0 (7.0, 12.0) | 9.0 (7.0, 12.0) | 10.0 (7.0, 13.0) | <0.001 |
| BMI, z-scores | 0.23 (-0.42, 1.01) | 0.24 (-0.43, 1.00) | 0.22 (-0.40, 1.04) | 0.93 |
| Respiratory symptoms, past12 months |  |  |  |  |
| Any wheeze | 1,439 (74%) | 1,117 (84%) | 322 (53%) | <0.001 |
| More than 3 attacks | 523 (27%) | 432 (32%) | 91 (15%) | <0.001 |
| Triggered by cold | 1,016 (52%) | 829 (62%) | 187 (31%) | <0.001 |
| Triggered by exercise | 1,097 (56%) | 850 (64%) | 247 (41%) | <0.001 |
| Triggered by pollen | 507 (26%) | 440 (33%) | 67 (11%) | <0.001 |
| Triggered by dust | 269 (14%) | 242 (18%) | 27 (4.4%) | <0.001 |
| Triggered by pets | 219 (11%) | 205 (15%) | 14 (2.3%) | <0.001 |
| Awakening due to wheeze | 612 (31%) | 529 (40%) | 83 (14%) | <0.001 |
| Dyspnoea due to wheeze | 844 (43%) | 716 (54%) | 128 (21%) | <0.001 |
| Respiratory emergency visits | 731 (38%) | 560 (42%) | 171 (28%) | <0.001 |
| Respiratory hospitalizations | 149 (7.7%) | 141 (11%) | 8 (1.3%) | <0.001 |
| Cough more than others | 959 (49%) | 702 (53%) | 257 (42%) | <0.001 |
| Cough for more than 4 weeks | 634 (33%) | 413 (31%) | 221 (36%) | 0.019 |
| Prior inhaled corticosteroid use<sup>#</sup> | 692 (40%) | 553 (48%) | 139 (24%) | < 0.001 |

Abbreviations: BMI, body mass index
p-value is derived by chi-squared test, <sup>#</sup>Information on prior inhaled cortico-steroid use was available using medical record and baseline questionnaire for 1,720 children (including 477 children with information taken from medical record).

Almost all children underwent spirometry and FeNO measurement, with valid results available for 1,825 (94%) and 1,850 (95%), respectively (Table 2). Overall, 916 (47%) children completed BDR, 261 (13%) exercise challenge testing, and 457 (23%) methacholine challenge testing. Spirometry completion exceeded 94% in all ages except children aged 5-6 years (82-90%) (Supplementary table 3).

**Table 2.** Availability of results for commonly performed diagnostic tests in all 5-17-year-old children with suspected asthma in the Swiss Paediatric Airway Cohort (N = 1,945)

|  | Test completed with valid results | Test results unavailable |  |
|  |  | Test incomplete or with invalid results* | Not performed (not attempted) |
|---|---|---|---|
| **Spirometry** | 1,825 (94%) | 120 (6%) | 0 (0%) |
| **Bronchodilator reversibility** | 916 (47%) | 9 (<1%) | 1,020 (52%) |
| **Fractional exhaled nitric oxide** | 1,850 (95%) | 79 (4%) | 16 (1%) |
| **Exercise challenge test** | 261 (13%) | 11 (1%) | 1673 (86%) |
| **Methacholine challenge test** | 457 (23%) | 14 (1%) | 1474 (76%) |
| **Allergy tests** | 1,789 (92%) | 14 (1%) | 142 (7%) |
| **Whole body plethysmography** | 1,439 (74%) | 59 (3%) | 447 (23%) |

\*Incomplete or invalid test results included spirometry of poor quality, inability to obtain a valid fractional exhaled nitric oxide measurement, exercise or methacholine challenge tests discontinued because of subjective symptoms, and skin prick tests as allergy tests with failed controls.

### Applicability of the ERS algorithm and distribution of each pathway

Overall, 1,386 (71%) of the 1,945 children reached a final algorithm outcome (Figure 1). Among 1,825 children with valid spirometry, 467 had abnormal spirometry and 1,358 had normal spirometry. Within the abnormal spirometry branch, 214 children reached an algorithm asthma diagnosis with a positive BDR, whereas 102 reached an outcome of asthma unlikely with a negative BDR and normal FeNO. Within the normal spirometry branch, 107 children reached an algorithm asthma diagnosis with elevated FeNO and a positive bronchial challenge test, whereas 42 reached an outcome of asthma unlikely with elevated FeNO and a negative bronchial challenge test. The largest group comprised children with normal spirometry and normal FeNO, for whom the algorithm recommended consideration of an alternative diagnosis (921 children).

**Figure 1.**
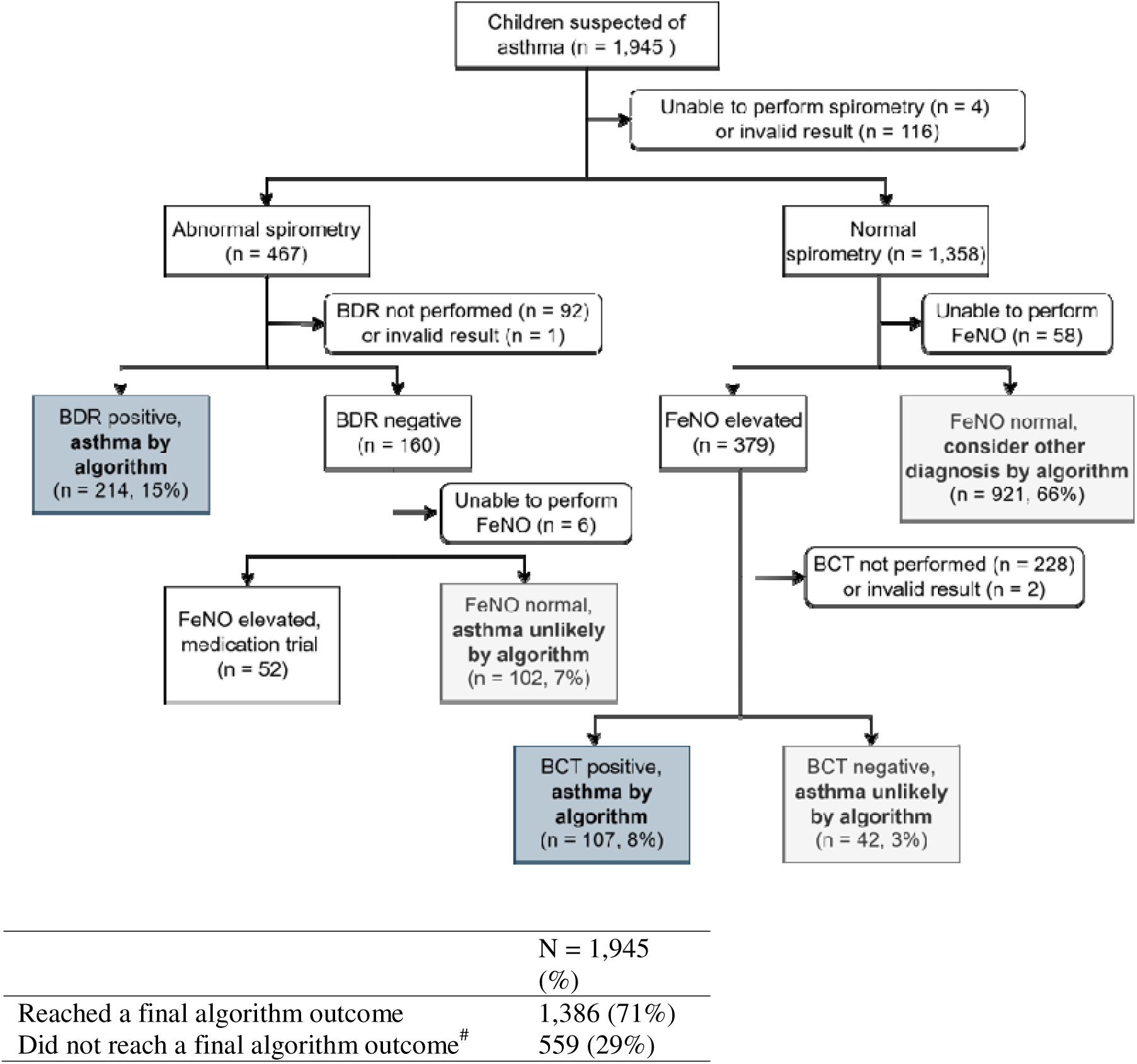
Application of the ERS diagnostic algorithm to 5-17-year-old children with suspected asthma in the Swiss Paediatric Airway Cohort using available test results. Abbreviations, BDR: bronchodilator reversibility test, FeNO: fractional exhaled nitric oxide, BCT: bronchial challenge test, bronchial challenge tests include exercise challenge test and methacholine challenge test. Numbers indicate the number of children. Percentages shown in the final pathway boxes are calculated among children who reached a final algorithm outcome (N = 1,386). ^#^Children who did not reach a final algorithm outcome had unavailable required test results or reached the medication trial step, which was not assessed in this study.

The remaining 559 (29%) children did not reach a final algorithm outcome because one or more required test results were unavailable or they reached the medication trial step. The most common reasons were the absence of bronchial challenge testing after normal spirometry and elevated FeNO (230/559, 41%), which was required to determine an algorithm outcome; unavailable or invalid spirometry at the first step of the algorithm (120/559, 23%), and BDR not completed after abnormal spirometry (93/559, 17%) (Supplementary table 4). Fifty-two children (9%) reached the medication trial step of the ERS algorithm and could not continue the pathway in our study. Physicians diagnosed asthma in 430 (77%) of the 559 children, based on clinical information and other available test results, including tests not specified in the corresponding algorithm pathway, such as BDR and bronchial challenge testing.

### Diagnostic performance of the ERS algorithm

Among the 1,386 children who reached a final algorithm outcome, the algorithm outcome was asthma in 321 (23%), whereas the physician diagnosed asthma in 906 (65%) (Table 3). Overall, the ERS algorithm showed a sensitivity of 33% (95%CI:30-36) and a specificity of 96% (95%CI:94-97), with a PPV of 94% (95%CI:91-96), a NPV of 43% (95%CI:40-46), and a Youden index of 0.29. Considering the entire study population of 1,945 children, the algorithm identified 301 (23%) of 1,336 children with physician-diagnosed asthma.

**Table 3.** Overall diagnostic performance of the ERS algorithm in children who reached a final algorithm outcome (N = 1,386).

| (a) Classification of ERS algorithm diagnosis against physician diagnosis |  |  |  |
|  | **Physician diagnosis:<br>Asthma** | **Physician diagnosis:<br>Not asthma** | **Total, n (%)** |
|---|---|---|---|
| **ERS algorithm: Asthma** | 301 | 20 | 321 (23%) |
| **ERS algorithm: Not asthma** | 605 | 460 | 1,065 (77%) |
| **Total, n (%)** | 906 (65%) | 480 (35%) | 1,386 (100%) |
| (b) Diagnostic accuracy of the ERS algorithm against physician diagnosis |  |  |  |
| **Diagnostic accuracy** | **Estimate % (95%CI)** |  |  |
| Sensitivity | 33 (30-36) |  |  |
| Specificity | 96 (94-97) |  |  |
| Positive predictive value | 94 (91-96) |  |  |
| Negative predictive value | 43 (40-46) |  |  |
| Youden's index | 0.29 |  |  |

Data is presented as number of children.
Abbreviation, 95%CI: 95% confidence interval

Agreement with physician diagnosis was highest in the pathways diagnosing asthma following positive BDR or positive bronchial challenge testing (96% and 89%, respectively) (Table 4). In the pathways not diagnosing asthma, 47% to 64% of the children nevertheless received a physician diagnosis of asthma. Among the largest subgroup of children with normal spirometry and normal FeNO, 56% received a physician diagnosis of asthma. Despite the ERS algorithm recommending consideration of alternative diagnoses, 47% underwent bronchial challenge testing and 26% underwent BDR testing, with 70% and 84% of those testing positive, respectively, receiving an asthma diagnosis (Supplementary table 5).

**Table 4.** Physician diagnosis according to the ERS algorithm diagnostic pathways in children who reached a final algorithm outcome (N = 1,386).

|  |  | **Physician diagnosis** |  |
|  | **n** | **Asthma** | **Not asthma** |
|---|---|---|---|
| **Algorithm diagnosis** | **1,386** | **906 (65%)** | **480 (35%)** |
| **Asthma by algorithm** | **321** | **301 (94%)** | **20 (6%)** |
| Abnormal spirometry and positive BDR | 214 | 206 (96%) | 8 (4%) |
| Normal spirometry, elevated FeNO and positive BCT | 107 | 95 (89%) | 12 (11%) |
| **Not asthma by algorithm** | **1,065** | **605 (57%)** | **460 (43%)** |
| Abnormal spirometry, negative BDR and normal FeNO | 102 | 65 (64%) | 37 (36%) |
| Normal spirometry, elevated FeNO and negative BCT | 42 | 20 (47%) | 22 (52%) |
| Normal spirometry and normal FeNO | 921 | 520 (56%) | 401 (44%) |

Abbreviations, BDR: bronchodilator reversibility test, FeNO: fractional exhaled nitric oxide, BCT: bronchial challenge test

### Diagnostic accuracy of the ERS algorithm according to ICS use

Using physician diagnosis as the reference standard, sensitivity and specificity were similar in children without and with ICS use at the clinical visit (sensitivity: 33% vs 32%; specificity: 95% vs 97%, respectively) (Supplementary table 6). We obtained similar results when we defined ICS use using medical records only.

### Diagnostic accuracy of the ERS algorithm using alternative reference standards

The diagnostic accuracy of the ERS algorithm was similar when using alternative reference standards (Supplementary table 7). Compared to the primary analysis, restricting the reference standard to definite asthma diagnoses (versus probable or not asthma) resulted in a small increase in sensitivity (42%) with a small decrease in specificity (92%). Using ICS use at 1-2 years of follow-up as an alternative reference standard had unchanged sensitivity (33%) and slightly lower specificity (86%), compared to the primary analysis.

## Discussion

In this large clinical cohort of nearly 2,000 school-age children referred to specialist care with suspected asthma, 71% reached a final ERS algorithm outcome. In these children, the ERS algorithm showed high specificity (96%) but low sensitivity (33%) for identifying asthma diagnosed by paediatric pulmonologists at the initial assessment. Children with normal spirometry and normal FeNO, for whom the ERS algorithm recommends consideration of alternative diagnoses and reassessment if symptoms persist, represented the largest diagnostic pathway, with almost half receiving a physician diagnosis of asthma.

The ERS algorithm had moderate applicability in Swiss routine specialist care. The two main reasons the algorithm could not be applied were invalid spirometry and not performing bronchial challenge testing although indicated by the algorithm. Invalid spirometry reflects the well-recognised challenges of obtaining reliable spirometry in young children (22). Logistical demands and broader clinical information than specified in the algorithm, including detailed symptom history and other test findings, likely influenced decisions to perform bronchial challenge testing. Similarly, clinicians may have interpreted test results in the context of the overall clinical assessment, and not only based on strict cut-offs, particularly when findings were borderline or discordant. These differences between routine clinical practice and the predefined algorithm may have reduced its applicability and contributed to disagreement with physician diagnosis.

The algorithm’s low sensitivity likely reflects the limited sensitivity of its component tests and how they are combined. Evidence reviews informing the ERS guidelines showed that spirometry, BDR, and FeNO each have limited sensitivity for asthma, while bronchial challenge testing has higher, but still imperfect, sensitivity (1). The largest algorithm pathway in our study, comprised children with normal spirometry and normal FeNO, almost half of whom physicians diagnosed with asthma. Although the ERS guideline notes that BDR may be considered despite normal spirometry when clinical suspicion remains high, BDR is not included routinely in the algorithm, and only children with elevated FeNO proceed to bronchial challenge testing. Consequently, many children diagnosed with asthma by physicians were not identified by the algorithm. Together, these features of the algorithm provide a plausible explanation for the low sensitivity and high specificity observed in our study. The similar diagnostic accuracy in children with and without ICS use is consistent with the ERS guideline recommendation that the algorithm can be applied irrespective of treatment status (1).

Few studies have evaluated combinations or sequences of diagnostic tests for asthma in children, with even fewer evaluating the ERS algorithm. Previous studies reported that combinations of spirometry, with or without BDR, and FeNO identify only a minority of children with asthma (23, 24). A Danish paediatric asthma clinic reported that 72 of 115 physician-diagnosed children fulfilled the ERS guideline criteria within the first two years of follow-up, corresponding to a sensitivity of 63% against physician diagnosis (25). The higher sensitivity compared with our study likely reflects the use of the broader ERS guideline criteria of two positive tests, including bronchial challenge testing, together with repeated testing during follow-up. A UK-based study, evaluating the ERS algorithm in 103 referred children undergoing a prospective standardised diagnostic work-up, showed perfect specificity (100%) and moderate sensitivity (56%), with the normal spirometry and normal FeNO pathway accounting for most disagreement with the expert panel diagnosis (26). Despite differences in study design and reference standard, these findings are consistent with our results.

Our findings highlight the importance of the ERS algorithm recommendation to reassess children with normal spirometry and normal FeNO when symptoms persist (1). This is consistent with the recognised variability of asthma and with recommendations for repeated objective assessments to confirm the diagnosis (1, 13, 27–29). This pathway was the largest source of missed asthma cases, suggesting that further testing at the initial assessment may be beneficial, especially in specialist settings, where children often already have persistent symptoms despite normal test results. Text Box 1 outlines potential strategies to improve asthma identification.

##### Text box 1: Potential strategies to improve asthma identification

– Strengthen reassessment and repeated testing when symptoms persist
– Consider BDR irrespective of baseline spirometry results (30, 31)
– Broaden indications for bronchial challenge testing, considering symptom history and other clinical findings in addition to FeNO (32–34)

A major strength of our study is the large multicentre cohort that reflects routine specialist care, enabling a comprehensive evaluation of the algorithm’s applicability, diagnostic pathways, and accuracy in a tertiary care setting. A limitation is that the ERS algorithm was applied retrospectively to available test results from clinics with different diagnostic practices, so its performance may differ when implemented prospectively (35). However, Swiss recommendations also incorporated the ERS algorithm, and our findings provide insight into its performance in routine specialist care outside a standardised study setting (36). Additionally, physician diagnosis incorporated test results that also form part of the ERS algorithm and may therefore have overestimated its performance. Nevertheless, we obtained similar results using an alternative reference standard that was independent of the index test. We assessed ICS use based on parental reports and medical records but lacked information on treatment adherence and exact timing, which may have led to misclassification of ICS use. Finally, our findings from tertiary paediatric pulmonology clinics may not be directly generalisable to primary care or other healthcare settings with different referral patterns or patient characteristics (37).

Our findings suggest that a single assessment using the ERS diagnostic algorithm in specialist care may be insufficient to identify all children with asthma because of its moderate applicability and low sensitivity. Clinical reassessment and further objective testing are needed to improve asthma identification in routine clinical practice.

## Acknowledgements

The authors would like to thank the children and families who took part in the SPAC study, the research assistants (S. Chellakudam, L. Mangalath, E. Schneider, and L. Volkart) for their contribution to data collection and entry, PedNet Bern for supporting data collection in Bern, and the members of the SPAC Study Team. Members of the current and past SPAC Study Team are: C. Ardura-Garcia (Institute of Social and Preventive Medicine); J. Barben (Children’s Hospital of Eastern Switzerland); S. Beck (University Children’s Hospital Zurich); L. Benz (University Children’s Hospital Zurich); D. Berger (Institute of Social and Preventive Medicine); C. Bernold (Children’s Hospital of Central Switzerland); C. Bieli (Cantonal Hospital Aarau); S. Blanchon (Lausanne University Hospital); M. Bullo (Inselspital); G. Buggle (University Children’s Hospital Zurich); C. Casaulta (Inselspital); C.C.M. de Jong (Inselspital); C. Fernandez-Elviro (Lausanne University Hospital); B. Frauchiger (Inselspital); S. Glick (Institute of Social and Preventive Medicine); M. Goutaki (Institute of Social and Preventive Medicine); S. Guerin (Lausanne University Hospital); B. Guerra (Institute of Social and Preventive Medicine); P. Heer (Children’s Hospital of Central Switzerland); M. Hitzler (Children’s Hospital of Central Switzerland); K. Hoyler (Private paediatric pulmonologist); K. Hrup (Children’s Hospital of Central Switzerland); P. Iseli (Cantonal Hospital Graubünden); A. Jochmann (University Children’s Hospital Basel); A. Jung (Children’s Hospital of Eastern Switzerland); E. Kieninger (Inselspital); I. Korten (Inselspital); T. Krasnova (Institute of Social and Preventive Medicine); L. Krüger (Private paediatric practice); C.E. Kuehni (Institute of Social and Preventive Medicine); Y.T. Lam (University Children’s Hospital Zurich); P. Latzin (Inselspital); M. Lurà (Children’s Hospital of Central Switzerland); R. Makhoul (Institute of Social and Preventive Medicine); M.C. Mallet (Institute of Social and Preventive Medicine); A. Moeller (University Children’s Hospital Zurich); E. Pedersen (Institute of Social and Preventive Medicine); N. Regamey (Children’s Hospital of Central Switzerland); I. Rochat (Lausanne University Hospital); F. Romero (Institute of Social and Preventive Medicine); M. Sasaki (Institute of Social and Preventive Medicine); T. Schürmann (Cantonal Hospital Aarau); E. Seidl (University Children’s Hospital Zurich); E. Sidler (Children’s Hospital of Central Switzerland); G. Signorelli (University Children’s Hospital Zurich); O. Sutter (Private paediatric practice); D. Trachsel (University Children’s Hospital Basel); J. Usemann (University Children’s Hospital Basel); B. Vomsattel (Inselspital); V. Weihrauch (Institute of Social and Preventive Medicine); S. Yammine (Inselspital).

## Author contributions

CK and MG conceptualised the study. CdeJ, AM, JU and NR recruited patients and took part in the investigation. MS conducted the analysis. CK and MG supervised the research. MS drafted the manuscript, and all authors contributed to its revision. All authors approved the final version of the manuscript.

## Data availability statement

SPAC study data is not deposited at an open access repository, as participants were not asked to give consent to have their data deposited publicly. Requests for partial datasets for specific analyses including individual patient data and a data dictionary defining each included field can be addressed to Prof Kuehni upon reasonable request.

