## Supplementary material for "Diagnostic performance of the ERS childhood asthma algorithm in routine specialist care"

**Supplementary methods**

**Definition of variables**

The following variables were defined using responses to the following questionnaire items:

- Cough more than others: “Do you think your child coughs more often than other children?”

- Respiratory emergency visits: “Has your child had an unplanned visit to a paediatrician or a hospital emergency department in the past 12 months for cough, wheeze, or asthma?”

- Respiratory hospitalisations: “Has your child been hospitalised in the past 12 months for cough, wheeze, or asthma?”

Body mass index z-scores were calculated based on the WHO 2007 References for School-age Children and Adolescents (5 to 19 years) (1).

**Diagnostic test procedures**

As per clinical protocols short-acting β2-agonist treatment was withhold at least 12 hours and any long-acting β2-agonist treatment was withheld for at least 24 hours prior to any lung function test or challenge test. Spirometry was performed in all nine centres according to international technical standards and local clinical protocols for paediatric lung function testing (2). Centres used Jaeger/Vyaire pulmonary function equipment (Vyaire Medical, Mettawa, IL, USA) with SentrySuite or JLAB software, SMART PFT BODY (Lemon Medical GmbH, Hammelburg, Germany), POCKET-SPIRO (Medical Electronic Construction [MEC] Brussels, Belgium), or MicroLoop MK8 (Micro Medical Ltd, Rochester, UK).

Bronchodilator reversibility (BDR) testing was performed routinely in all children in some centres and selectively in others, primarily when spirometry or whole-body plethysmography suggested airflow obstruction. Criteria used in clinical practice included FEV₁, FEV₁/FVC, MEF_25-75_, flow-volume curve shape, and increased airway resistance. Centres administered 200-400 μg salbutamol by pressurised metered-dose inhaler with spacer and repeated spirometry after approximately 10–15 minutes.

Fractional exhaled nitric oxide (FeNO) was measured in all nine centres according to international technical standards and local clinical protocols (3). Most measurements used the single-breath online method with the ANALYZER CLD 88 sp (Eco Medics AG, Dürnten, Switzerland; seven centres), NIOX VERO (NIOX Group plc, Oxford, UK; two centres) or FeNObreath (Bedfont Scientific Ltd, Maidstone, UK; one centre). A small proportion of measurements used multiple-breath online or offline methods with the ANALYZER CLD 88 sp.

Exercise challenge testing was performed in eight centres using a treadmill or bicycle ergometer according to local clinical protocols. Exercise intensity generally targeted a heart rate of approximately 80-95% of predicted maximum (220 − age), with post-exercise spirometry performed repeatedly for up to 15-30 minutes. Exact exercise duration and timing of post-exercise measurements varied between centres.

Methacholine challenge testing was performed in eight centres according to local clinical protocols. Methacholine was administered in increasing doses with repeated spirometry to assess the bronchial response. Dose protocols varied between centres and, in some centres, changed during the study period.

**Supplementary table 1. Cut-off of a positive test used to analyse the performance of the ERS algorithm in current analysis**

|  | **Cut-off of positive test** |
| --- | --- |
| **Spirometry** | FEV1/FVC < LLN or <80% or FEV1 < LLN or 80% predicted |
| **Bronchodilator reversibility** | Increase in FEV1 ≥12% and/or ≥200 mL compared to the baseline FEV1 |
| **Fractional exhaled nitric oxide** | ≥25 ppb for all methods |
| **Exercise challenge test** | Fall in FEV1 of >10% from baseline |
| **Methacholine challenge test** | Centre-specific cut-offs of PD20 were applied (generally < 0.7 mg or <1.0 mg) |

LLN: lower limit of normal calculated using GLI-2012 reference equations (4), FEV1: Forced Expiratory Volume in 1 second, FVC: Forced Vital Capacity, ppb: parts per billion, PD20: cumulative provocative dose causing a 20% fall in FEV1

**Supplementary table 2. Main diagnosis of children who were not diagnosed with asthma in SPAC (N = 609)**

| **Final main diagnosis** | **n (%)** |
| --- | --- |
| Exercise-related diagnoses |  |
| Extra-thoracic dysfunctional breathing | 92 (15%) |
| Thoracic dysfunctional breathing | 83 (14%) |
| Exercise-induced symptoms of unknown aetiology | 67 (11%) |
| Cough-related diagnoses |  |
| Cough of unknown or other aetiology | 69 (11%) |
| Upper airway cough | 57 (9%) |
| Bronchial hypersensitivity (no clinical asthma) | 36 (6%) |
| Postinfectious cough | 23 (4%) |
| Habitual cough | 6 (1%) |
| Upper airway diagnoses |  |
| Allergic rhinitis/allergy related respiratory symptoms | 88 (14%) |
| Other upper airway diagnoses | 12 (2%) |
| Chronic rhinosinusitis | 4 (1%) |
| Infection related diagnoses |  |
| Respiratory tract infections | 20 (3%) |
| Protracted bacterial bronchitis | 15 (3%) |
| Other diagnoses | 39 (6%) |

**Supplementary table 3. Proportion of children with completed spirometry by age year**

| **Age (years)** | **Total N** | **Completed, n (%)** |
| --- | --- | --- |
| 5 | 229 | 187 (81.7%) |
| 6 | 208 | 187 (89.9%) |
| 7 | 189 | 178 (94.2%) |
| 8 | 188 | 181 (96.3%) |
| 9 | 182 | 172 (94.5%) |
| 10 | 184 | 180 (97.8%) |
| 11 | 175 | 172 (98.3%) |
| 12 | 170 | 166 (97.6%) |
| 13 | 167 | 159 (95.2%) |
| 14 | 143 | 138 (96.5%) |
| 15 | 83 | 78 (94%) |
| 16 | 23 | 23 (100%) |
| 17 | 4 | 4 (100%) |

**Supplementary table 4. Steps at which children could not be assessed by the ERS algorithm because of unavailable test results, and corresponding physician diagnoses**

|  | **n** | **Physician diagnosis** | |
| --- | --- | --- | --- |
|  |  | **Asthma** | **Not asthma** |
| **Total** | **559** | **430 (77%)** | **129 (23%)** |
| Spirometry could not be performed (n = 14) or invalid result (n = 106) | 120 | 84 (70%) | 36 (30%) |
| Spirometry abnormal and BDR not performed (n = 92) or invalid BDR result (n = 1) | 93 | 63 (69%) | 30 (31%) |
| Spirometry abnormal, BDR negative and FeNO could not be performed | 6 | 5 (83%) | 1 (17%) |
| Spirometry abnormal, BDR negative, FeNO elevated and medication trial not performed | 52 | 48 (92%) | 4 (8%) |
| Spirometry normal and FeNO could not be performed | 58 | 35 (60%) | 23 (40%) |
| Spirometry normal, FeNO elevated and BCT not performed (n = 228) or invalid result (n = 2) | 230 | 195 (85%) | 35 (15%) |

“Could not be performed” indicates that the test was planned but could not be completed because of patient-related or logistical reasons, whereas “not performed” indicates that the test was not planned as part of the clinical assessment. Abbreviations, BDR: bronchodilator reversibility test, FeNO: fractional exhaled nitric oxide, BCT: bronchial challenge test.

**Supplementary table 5. Diagnostic tests performed and corresponding physician diagnosis in children with normal spirometry, shown by the level of FeNO**

|  | | **N** | **Physician diagnosis** | |
| --- | --- | --- | --- | --- |
|  |  |  | **Asthma (%)** | **Not asthma (%)** |
| **All children with normal spirometry** | | **1,288** | **829 (64%)** | **469 (36%)** |
| **Spirometry normal and FeNO elevated: proceed to bronchial challenge test by ERS algorithm** | | **379** | **310 (82%)** | **69 (18%)** |
| BCT completed^#^  (n = 149) | Positive (asthma by ERS algorithm) | 107 | 95 (89%) | 12 (11%) |
|  | Negative (asthma unlikely by ERS algorithm) | 42 | 20 (48%) | 22 (52%) |
| BDR completed  (n = 144) | Positive | 45 | 43 (96%) | 2 (4%) |
|  | Negative | 99 | 86 (87%) | 13 (13%) |
| No BCT or BDR completed (n = 86) | | 86 | 66 (77%) | 20 (23%) |
| **Spirometry normal and FeNO normal: consider differential diagnosis by ERS algorithm** | | **921** | **520 (56%)** | **401 (44%)** |
| BCT completed^#^  (n = 434) | Positive | 242 | 168 (70%) | 72 (30%) |
|  | Negative | 191 | 60 (31%) | 131 (69%) |
| BDR completed  (n = 237) | Positive | 51 | 43 (84%) | 8 (16%) |
|  | Negative | 186 | 114 (61%) | 72 (39%) |
| No BCT or BDR completed (n = 253) | | 250 | 135 (54%) | 118 (46%) |

Abbreviations, BDR: bronchodilator reversibility test, FeNO: fractional exhaled nitric oxide, BCT: bronchial challenge test. ^#^Among children with normal spirometry, 18 with elevated FeNO and 86 with normal FeNO had both a bronchial challenge test and BDR available; these children are included in the bronchial challenge test rows only.

**Supplementary table 6: Diagnostic performance of the ERS algorithm using physician diagnosis as reference standard in children with or without inhaled corticosteroid (ICS) use at the clinical visit**

|  | N | TP | FN | FP | TN | Sensitivity  (95%CI) | Specificity  (95%CI) | PPV  (95%CI) | NPV  (95%CI) | Youden's index |
| --- | --- | --- | --- | --- | --- | --- | --- | --- | --- | --- |
| No use | 740 | 132 | 278 | 16 | 314 | 32 (28-37) | 95 (92-97) | 89 (83-94) | 53 (49-57) | 0.27 |
| With use | 494 | 125 | 254 | 3 | 112 | 33 (28-38) | 97 (93-99) | 98 (93-100) | 30 (26-36) | 0.3 |

(a) ICS use defined using questionnaire or medical record

(b) ICS use defined by medical record only (sensitivity analysis)

|  | N | TP | FN | FP | TN | Sensitivity  (95%CI) | Specificity  (95%CI) | PPV  (95%CI) | NPV  (95%CI) | Youden's index |
| --- | --- | --- | --- | --- | --- | --- | --- | --- | --- | --- |
| No use | 200 | 41 | 77 | 3 | 79 | 35 (26-44) | 96 (90-99) | 93 (81-99) | 51 (43-59) | 0.31 |
| With use | 137 | 35 | 69 | 0 | 33 | 34 (25-44) | 100 (89-100) | 100 (90-100) | 32 (23-42) | 0.34 |

Abbreviations, TP: true positive, FN: false negative, FP: false positive, TN: true negative, PPV: positive predictive value, NPV: negative predictive value

**Supplementary table 7: Diagnostic performance of the ERS algorithm in children using alternative reference standards**

|  | N | TP | FN | FP | TN | Sensitivity  (95%CI) | Specificity  (95%CI) | PPV  (95%CI) | NPV  (95%CI) | Youden's index |
| --- | --- | --- | --- | --- | --- | --- | --- | --- | --- | --- |
| 1. Physician diagnosis: definite asthma as asthma (vs probable/no asthma) | | | | | | | | | | |
|  | 1,386 | 261 | 362 | 60 | 703 | 42 (38-46) | 92 (90-94) | 81 (77-85) | 66 (63-69) | 0.34 |
| 2. Inhaled cortico-steroid use at 1-2y follow-up as asthma (vs no use) ^#^ | | | | | | | | | | |
|  | 891 | 146 | 291 | 64 | 390 | 33 (29-38) | 86 (82-89) | 70 (63-76) | 57 (54-61) | 0.19 |

^#^ We defined asthma by reported use of inhaled corticosteroids (ICS) or ICS combined with long-acting beta-agonist (ICS-LABA) treatment at the 1-year (or 2-year when unavailable) follow-up questionnaire
